# Characterizing Care Engagement in Adults With Hypertension Using Electronic Health Records: A Longitudinal Phenotyping Study

**DOI:** 10.64898/2026.12.29.26371719

**Authors:** Jiancheng Ye, Sai Praneeth Kumar

## Abstract

**Background:** Blood pressure control requires sustained care. How recorded contact changes after hospital admission in adults with hypertension and how analytic methods influence engagement phenotypes remain unclear.

**Methods:** In this retrospective cohort study, we identified adults with hypertension in MIMIC-IV datasets. For patients with at least two admissions, we summed admissions, recorded blood pressure readings, and antihypertensive orders in consecutive 90-day windows to measure engagement. We fitted latent class mixed models with one to five classes to the first 12 windows and applied K-means clustering to patients with 12 complete windows and to the full longitudinal cohort. We compared in-hospital mortality across clusters.

**Results:** We identified 89,373 adults with hypertension. The longitudinal cohort included 48,942 patients. The selected model (relative entropy, 0.898; mean assigned-class probabilities, 0.87 - 0.96) identified Chronic Low Engagement (87.8%), High-Intensity Dropout (7.8%), Moderate Stable (3.7%), and Late-Rising (0.7%) as the four engagement classes. The two largest classes varied little across models with three to five classes. K-means classified 64.3% of the 12-window subset and 67.2% of the full cohort as having low engagement. Of the 23.5 percentage points separating the estimates, 20.5 remained when both methods were applied to the same patients. In-hospital mortality ranged from 5.0% in the low-engagement cluster to 18.2% in a high-engagement cluster (*P* < .001, unadjusted).

**Conclusions:** Low recorded engagement predominated after admission. Its estimated prevalence depended more on method than on cohort restriction. Higher mortality among patients with intensive contact suggests that such contact may reflect illness severity.

## INTRODUCTION

High systolic blood pressure accounted for over 10.8 million deaths worldwide[1]. About 1.28 billion adults aged 30 to 79 years had hypertension, yet only 23% of women and 18% of men with hypertension had their blood pressure under control [2]. Despite the availability of effective, low-cost treatment, poor blood pressure control persists [3, 4]. One challenge is sustaining care over the many years that patients need blood pressure monitoring, treatment, and reassessment [5]. In clinical studies, about half of patients prescribed an antihypertensive drug stop taking it within a year [6]. Among patients with hypertension and diabetes, more frequent visits are associated with faster normalization of blood pressure [7]. Conversely, a delay of more than 2.7 months between treatment intensification and follow-up is associated with a higher risk of cardiovascular events or death [8].

Most measures of engagement capture a single time point or a single aspect of care. Surveys assess patient activation, the skills and confidence patients need to participate in their care [9]. Pharmacy records provide measures of medication adherence and persistence [10]. Studies of retention in HIV care examine visit constancy and gaps in care of six months or longer [11]. In hypertension care, studies have assessed retention using attendance within prespecified follow-up intervals, longitudinal retention curves, and time to loss to follow-up [12, 13]. Trajectory analyses have identified distinct patterns of medication adherence over time [14, 15], including adherence to antihypertensive drugs among older adults [16]. Researchers studying hypertension care in China identified four trajectories of monthly outpatient visits in Yichang [17] and four trajectories of continuity of care over six years in Yuhuan [18]. A recent analysis of electronic health records (EHRs) from 26,710 patients likewise identified four trajectories of recorded contact. Administrative censoring was most common in the groups with the least contact [19]. Each hypertension study modeled a single dimension of contact. To our knowledge, none combined admissions, blood pressure monitoring, and prescribing in a single longitudinal measure or examined how the choice of analytic method influenced the resulting phenotypes.

EHRs make large-scale analyses of engagement feasible. Data-driven phenotyping has identified clinically distinct subgroups of patients with type 2 diabetes [20], heart failure with preserved ejection fraction [21], and chronic obstructive pulmonary disease [22]. Developing phenotypes that capture change over time is a recognized priority [23]. Interpreting these phenotypes requires care because health records reflect both how care is delivered and the patient’s clinical condition [24]. The timing of a laboratory order can predict survival more accurately than the test result [25], and a patient’s presence in an EHR can itself convey information about illness [26, 27]. An engagement phenotype derived from EHRs thus describes a pattern of recorded contact. Its clinical meaning requires independent assessment. Within a learning health system, validated engagement phenotypes could be evaluated prospectively to determine whether their use improves follow-up and clinical outcomes [28]. The choice of analytic method introduces further uncertainty. K-means clustering groups patients by the distances between their feature vectors [29], whereas latent class mixed models estimate class-specific trajectories and each patient’s probability of belonging to each class [30, 31]. When the methods yield groups of different sizes, researchers may attribute the discrepancy to the greater flexibility of the latent class model even if the samples also differ.

We used MIMIC-IV, a freely accessible hospital database [32], to characterize engagement over time among adults with hypertension. Our objectives were to (1) construct a panel of recorded engagement in 90-day windows, (2) identify engagement trajectories using latent class mixed models, with K-means clustering as a comparative analysis, (3) distinguish the contributions of cohort restriction and analytic method to the estimated size of the low-engagement group, and (4) compare in-hospital mortality across engagement clusters as a preliminary assessment of clinical relevance.

## METHODS

### Study design and data source

We conducted a retrospective cohort study using MIMIC-IV version 2.2 [32, 33], available through PhysioNet [34]. MIMIC-IV contains de-identified records of adults admitted to the emergency department or an intensive care unit at Beth Israel Deaconess Medical Center in Boston, Massachusetts, between 2008 and 2019. A patient-specific shift in all dates preserves the intervals between events for each patient [32]. The dataset includes 299,712 patients, 431,231 admissions, 4,756,326 diagnosis records, 6,439,169 entries in the Online Medical Record (OMR) table, and 15,416,708 prescription records. The OMR table contains blood pressure readings and other measurements from inpatient and outpatient visits [32]. We obtained access under the PhysioNet data use agreement after completing the required training. The institutional review board of Beth Israel Deaconess Medical Center approved data sharing and waived the requirement for informed consent [32]. Reporting was guided by the RECORD statement for studies using routinely collected health data [35] and the GRoLTS checklist for latent trajectory studies [36].

### Study population

We identified patients using ICD-9-CM and ICD-10-CM codes. Eligible patients were at least 18 years old and had a qualifying code at one or more admissions. The index date was the date of the first admission recorded in MIMIC-IV, regardless of whether hypertension was coded at that admission. We assembled the longitudinal cohort from patients identified by the screening code set who had at least two admissions.

### Engagement measures

We divided follow-up into consecutive 90-day windows numbered from 0. Window 0 began on the index date. For each patient in each window, we counted hospital admissions, blood pressure entries in the OMR table (including positional readings), and antihypertensive drug orders in the prescriptions table. We identified antihypertensive drugs using 19 search terms for drug names (amlodipine, atenolol, bisoprolol, carvedilol, chlorthalidone, clonidine, enalapril, enalaprilat, hydrochlorothiazide, irbesartan, lisinopril, losartan, metoprolol, nifedipine, olmesartan, sacubitril-valsartan, spironolactone, triamterene, and valsartan). OMR entries include dates but no times. We excluded entries on the index date because we could not determine whether they followed admission. Each patient’s panel ended with the window containing the last recorded event of any of the three types.

The engagement score for each window was the unweighted sum of the three counts. These components represented contact, monitoring, and treatment. We weighted them equally because no empirical evidence supported alternative weights. The score measures recorded activity and has not been validated against measures of retention or adherence, such as the medication possession ratio or the proportion of days covered [10, 14]. Table 1 defines the study terms. The 180-day threshold for a care gap corresponds both to the longest recommended follow-up interval once blood pressure is controlled [37] and to the six-month gap used in retention research [11].

**Table 1.** Operational definitions.

| **Term** | **Definition** |
|---|---|
| Index date | First admission recorded in MIMIC-IV, whether or not hypertension was coded at that encounter |
| Window | Consecutive 90-day interval counted from the index date; window 0 starts on the index date |
| Panel | All windows of a patient, from window 0 to the window of the last recorded admission, blood pressure reading, or antihypertensive order |
| 12-window subset | Patients whose panel includes windows 0 to 11, that is, with at least one recorded event 990 days or more after the index date |
| Engagement score | Unweighted sum of hospital admissions, blood pressure entries, and antihypertensive orders in a window |
| Care gap | Interval of more than 180 days between two consecutive admissions, measured from admission dates |
| Care-gap window | Window without an admission that directly follows another window without an admission; a window-level approximation of a care gap |
| Dropout | Part of a phenotype name that denotes a steep early fall in the engagement score; it does not denote loss to follow-up or the end of care |
| Low-engagement group | Group with the lowest sustained level of recorded activity: the Severe Early Dropouts cluster in the 12-window subset, the low-engagement cluster in the full longitudinal cohort and in the extended sample, and the Chronic Low Engagement class in the latent class model |

### Window length

Two considerations guided our choice of 90-day windows. The guideline in effect at the end of the study period recommended monthly reassessment until blood pressure was controlled and reassessment every three to six months thereafter [37]. Follow-up delays exceeding 2.7 months have also been associated with adverse outcomes [8]. To assess sensitivity to window length, we repeated K-means clustering in all 89,373 adults using 30-, 60-, 90-, and 180-day windows. We measured agreement with the 90-day solution using the adjusted Rand index (ARI) [38].

### K-means clustering

For the K-means analysis, we characterized each patient using six features. Three were the mean counts per window of admissions, blood pressure readings, and antihypertensive orders. The others were the mean engagement score, the percentage of windows without an admission, and the percentage of care-gap windows. We standardized the features and ran the algorithm using Euclidean distance, 10 initializations, and a fixed random seed. We compared solutions with two to six clusters using the silhouette coefficient [39] and the Davies–Bouldin index [40] and retained four clusters. Because distance-based clustering is poorly suited to skewed counts with many zeros, we used the clusters only for descriptive purposes.

The primary K-means analysis included only patients with complete data for windows 0 to 11 (the 12-window subset). Because panels ended with the last recorded event, inclusion required at least one event 990 days or more after the index date. We repeated the analysis in the full longitudinal cohort, averaging features over each patient’s entire panel. We also repeated the analysis in an extended sample of 42,416 patients from that cohort to calculate internal validity indices and compare mortality across clusters. We named the phenotypes according to their cluster profiles.

### Latent class mixed models

We fitted latent class mixed models to engagement scores in windows 0 to 11. We estimated the models by maximum likelihood using the *hlme* function in the R package lcmm (version ≥ 2.1) [30]. For patient *i* in class *g* at window *t*, the model was

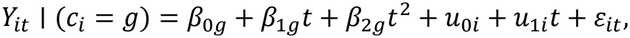

where the β terms denote class-specific fixed effects, *u*_0_*_i_* and *u*_1_*_i_* denote the patient-specific random intercept and slope, respectively, and *ε_it_* is an independent Gaussian residual. The random effects shared an unstructured covariance matrix across classes. We modeled class membership using multinomial logistic regression with intercepts only. Under the missing-at-random assumption, we included all available windows, allowing panel length to vary across patients.

We fitted models with one to five classes. For each multiclass model, we used a single set of starting values generated automatically from the one-class model, without repeated random starts. Convergence required the package’s criteria for parameters, log-likelihood, and second derivatives each to fall below 10^-4^. We selected the number of classes primarily on the basis of the Bayesian information criterion (BIC). We also considered the Akaike information criterion (AIC), relative entropy (values of 0.80 or higher indicated good separation), and the distinctness of the trajectories [31, 41, 42]. As an additional check, we calculated the integrated completed likelihood (ICL), which adds a penalty for classification uncertainty to the BIC [43]. We assessed classification quality using the mean posterior probability of the assigned class (acceptable above 0.70), the odds of correct classification (acceptable above 5), and the percentages of patients whose highest posterior probability exceeded 0.70, 0.80, and 0.90 [42]. To assess stability, we compared estimates for corresponding classes across models.

### Separating the effects of cohort and method

Comparing K-means results in the 12-window subset with latent class results in the full longitudinal cohort confounds the choice of method with differences in cohort composition. We therefore separated the difference in the proportion of patients classified as having low engagement into two components. To estimate the cohort component, we subtracted the K-means proportion in the 12-window subset from the K-means proportion in the full longitudinal cohort. To estimate the method component, we subtracted the K-means proportion from the latent class proportion, both calculated in the full longitudinal cohort.

### In-hospital mortality

We identified in-hospital deaths from the admissions table and compared mortality across the four clusters in the extended sample using the Pearson χ^2^ test. We measured effect size using Cramér’s *V* and calculated risk ratios with 95% confidence intervals (CIs) using the low-engagement cluster as the reference group. We used the Wilson method to calculate CIs for proportions.

### Statistical analysis

We report continuous variables as means with standard deviations (SDs) or medians with interquartile ranges (IQRs) and categorical variables as counts and percentages. We used Wald tests for fixed effects. All tests were two-sided, with a significance level of 0.05. We processed the data and performed clustering in Python using pandas and scikit-learn and fitted latent class models in R.

## RESULTS

### Study population

Of 299,712 patients in MIMIC-IV, 89,475 met the screening definition of hypertension and 89,373 met the refined definition based on 107 codes (Figure 1). The longitudinal cohort comprised 48,942 patients with at least two admissions (54.7% of those identified by the screening set). Of these, 48,846 (99.8%) also met the refined definition. The longitudinal cohort contributed 742,405 patient-windows. In total, 23,883 patients (48.8%) had complete data for windows 0 to 11.

**Figure 1.**
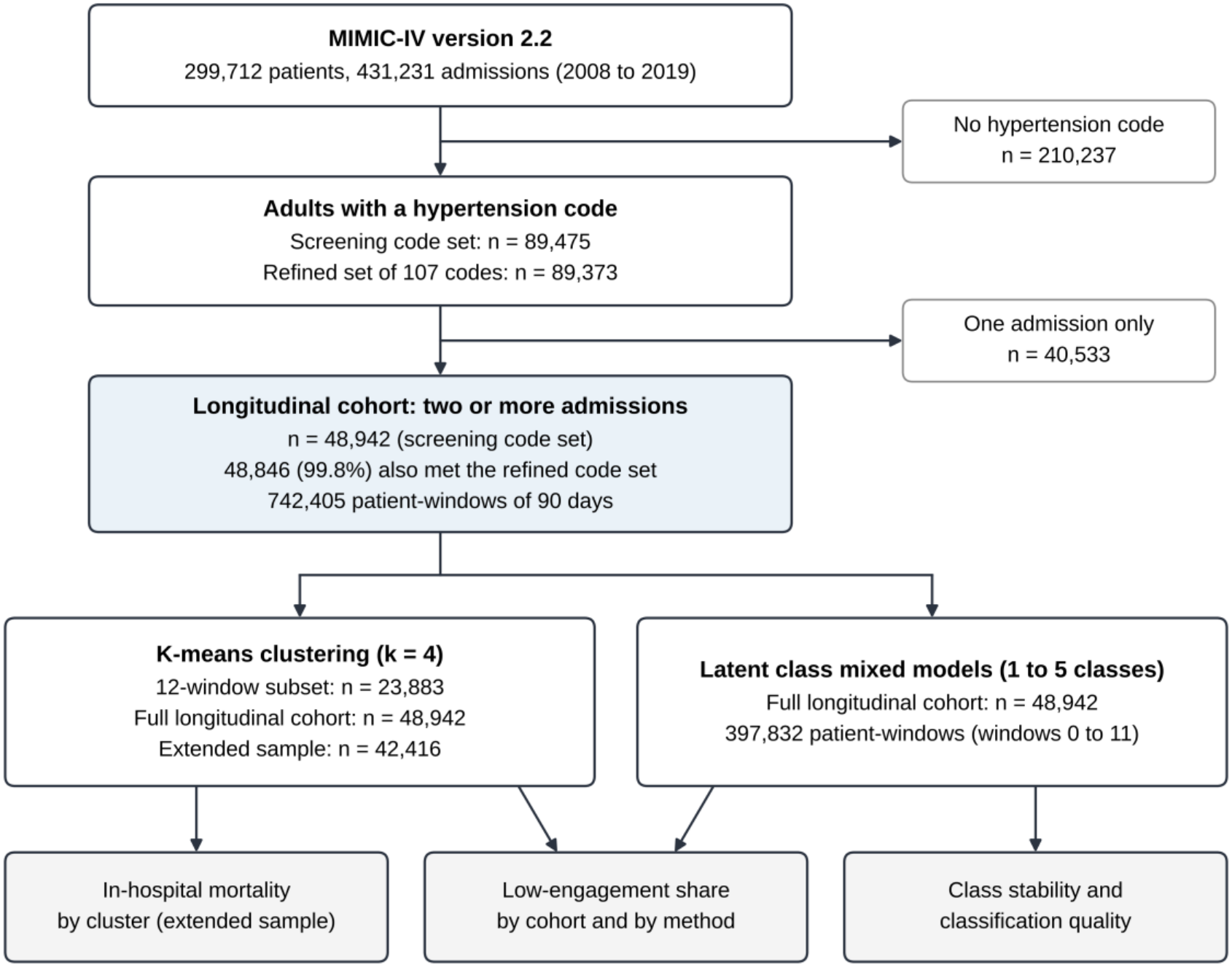
Cohort assembly and analytic design. The screening code set was used to build the longitudinal cohort; the refined set of 107 codes defines the final adult cohort. The extended sample comprised 42,416 patients from the longitudinal cohort.

Table 2 summarizes baseline characteristics. The mean age was 66.6 years (SD, 15.2), and 48.8% of patients were female. Most patients were White (67.7%) or Black or African American (14.0%).

**Table 2.** Baseline characteristics of adults with hypertension (n = 89,475)

| **Characteristic** | **Value** |
|---|---|
| **Age, years<sup>a</sup>** |  |
| Mean (SD) | 66.6 (15.2) |
| Median (IQR) | 67 (57–79) |
| **Sex, n (%)** |  |
| Female | 43,664 (48.8) |
| Male | 45,811 (51.2) |
| **Race or ethnicity, n (%)<sup>b</sup>** |  |
| White | 60,594 (67.7) |
| Black or African American | 12,501 (14.0) |
| Hispanic or Latino | 3,947 (4.4) |
| Asian | 2,697 (3.0) |
| Other | 4,282 (4.8) |
| Unknown | 5,454 (6.1) |

Characteristics are shown for the 89,475 adults identified by the screening code set; the refined code set identified 89,373.
<sup>a</sup>Age is the MIMIC-IV anchor age.
<sup>b</sup>Recorded at the index admission.
Abbreviations: IQR, interquartile range; SD, standard deviation.

### Continuity of care and recorded engagement

Among the 89,373 adults in the refined cohort, the median number of admissions was 2 (IQR, 1–3), and 33,955 patients (38.0%) had at least one care gap (Table 3). The distribution of each patient’s longest interval between admissions was highly skewed, with a median of 20 days, a 75th percentile of 608 days, and a maximum of 4,330 days. The interval between first and last admission showed similar skewness (median, 22 days; maximum, 4,379 days). In the longitudinal cohort, the median panel length was 11 windows (IQR, 4–24). The median engagement score per window was 1 (IQR, 0–3), and the mean was 2.18 (SD, 3.75). Of all patient-windows, 78.4% included no admission and 65.6% qualified as care-gap windows. When calculated separately for each patient and then averaged across patients, these percentages were lower (58.6% and 44.7%, respectively) because patients with short panels had few empty windows.

**Table 3.** Continuity of care and recorded engagement.

| **Measure** | **Value** | **Maximum** |
|---|---|---|
| ***Adults with hypertension, refined code set (n = 89,373)*** |  |  |
| Admissions per patient, median (IQR) | 2 (1–3) | 238 |
| Longest interval between consecutive admissions, days, median (IQR)<sup>a</sup> | 20 (0–608) | 4,330 |
| Time from first to last admission, days, median (IQR)<sup>a</sup> | 22 (0–921) | 4,379 |
| Patients with a care gap, n (%) | 33,955 (38.0) | – |
| ***Longitudinal cohort, per patient (n = 48,942)*** |  |  |
| Windows, median (IQR) | 11 (4–24) | 53 |
| Admissions, median (IQR) | 3 (2–5) | 238 |
| Blood pressure readings, median (IQR) | 6 (0–24) | 658 |
| Antihypertensive orders, median (IQR) | 5 (2–12) | 301 |
| Windows without an admission, %, mean (SD) | 58.6 (32.8) | 98.0 |
| Care-gap windows, %, mean (SD) | 44.7 (32.0) | 96.1 |
| ***Longitudinal cohort, per patient-window (n = 742,405)*** |  |  |
| Engagement score, mean (SD) | 2.18 (3.75) | – |
| Engagement score, median (IQR) | 1 (0–3) | 95 |
| Windows without an admission, n (%) | 581,754 (78.4) | – |
| Care-gap windows, n (%) | 487,171 (65.6) | – |

<sup>a</sup>Patients with a single admission were assigned a value of 0.
Care gaps and care-gap windows are defined in Table 1. –, not applicable. Abbreviations: IQR, interquartile range; SD, standard deviation.

### K-means phenotypes

We retained four clusters in the 12-window subset. The silhouette coefficient (0.432) and Davies–Bouldin index (1.03) indicated modest separation. Table 4 summarizes the cluster profiles, and Figure 2a shows their trajectories. Among Severe Early Dropouts (64.3%), the mean engagement score fell from 4.1 in window 0 to 0.7 in window 1 and remained below 1.0 thereafter. Among Intermittent Engagers (26.1%), the mean score fell from 5.6 to 1.8 and then ranged from 1.5 to 2.2. Sustained Engagers (4.5%) had the most admissions (mean, 22.9; median, 17) and antihypertensive orders. Their mean score ranged from 4.4 to 4.8 after window 0. BP-Monitored Intermittent Engagers (5.1%) had the highest mean score (6.45). Blood pressure readings accounted for 83% of this score, with a mean of 5.35 readings per window compared with 0.60 to 1.36 in the other clusters (Figure 2b).

**Figure 2.**
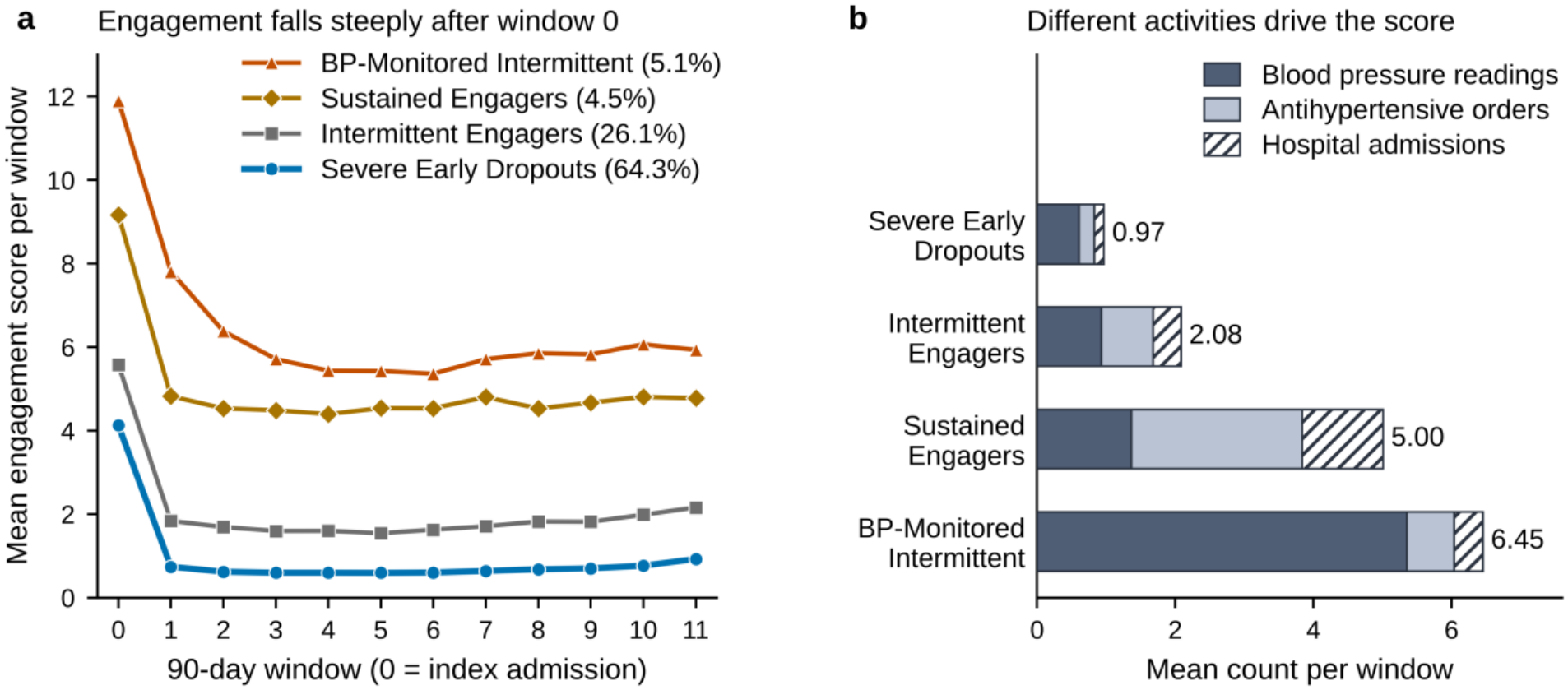
K-means engagement phenotypes in the 12-window subset (n = 23,883). (a) Mean engagement score in each 90-day window; window 0 contains the index admission. (b) Mean number of blood pressure readings, antihypertensive orders, and hospital admissions per window; the number at the end of each bar is the mean engagement score. BP, blood pressure.

**Table 4.** Characteristics of the K-means engagement phenotypes in the 12-window subset.

| **Characteristic** | **Severe Early Dropouts** | **Intermittent Engagers** | **Sustained Engagers** | **BP-Monitored Intermittent Engagers** |
|---|---|---|---|---|
| Patients, n (%) | 15,346 (64.3) | 6,240 (26.1) | 1,083 (4.5) | 1,214 (5.1) |
| *Mean per 90-day window* |  |  |  |  |
| Engagement score | 0.97 | 2.08 | 5.00 | 6.45 |
| Hospital admissions | 0.14 | 0.40 | 1.17 | 0.41 |
| Blood pressure readings | 0.60 | 0.93 | 1.36 | 5.35 |
| Antihypertensive orders | 0.22 | 0.75 | 2.47 | 0.68 |
| *Percentage of windows* |  |  |  |  |
| Without an admission | 88.3 | 69.9 | 39.6 | 72.4 |
| Care-gap windows | 77.7 | 49.3 | 18.5 | 54.4 |
| *Entire observation period<sup>a</sup>* |  |  |  |  |
| Admissions, mean (SD) | 4.1 (3.3) | 8.5 (5.9) | 22.9 (18.0) | 8.1 (6.1) |
| Admissions, median | 3 | 7 | 17 | 6 |
| First to last admission, days, median | 2,010 | 1,788 | 1,894 | 1,450 |
| Patients with a care gap, % | 98.0 | 99.5 | 96.6 | 97.4 |

Phenotype names describe cluster profiles; *dropout* is defined in Table 1.
<sup>a</sup>Calculated for the 23,846 patients who also met the refined code definition (15,321, 6,233, 1,079, and 1,213, respectively).
Abbreviations: BP, blood pressure; SD, standard deviation.

Mean scores declined by 34% to 82% across the four phenotypes between windows 0 and 1. The study design accounts for part of this decline because every patient had an admission in window 0. The proportion of care-gap windows ranged from 18.5% among Sustained Engagers to 77.7% among Severe Early Dropouts. Patients in the latter cluster continued to return to the hospital. The median interval between their first and last admissions was 2,010 days (5.5 years), and 98.0% had at least one care gap.

The 30-day and 60-day windows yielded the same cluster assignments as the 90-day windows (ARI, 1.000 for both). Agreement with the 90-day solution was poor for 180-day windows (ARI, 0.422) (Supplementary Table S1).

### Number of latent classes

The latent class analysis included all available observations in windows 0 to 11 for 48,942 patients (397,832 patient-windows; mean, 8.1 per patient). All five models met the convergence criteria. Model fit improved with each additional class through four classes (Table 5). The BIC decreased by 33,992 from one to two classes, by 11,895 from two to three, and by 5,928 from three to four. Adding a fifth class yielded the same log-likelihood as the four-class model (-1,033,814), increased the BIC by 43, and reduced relative entropy from 0.898 to 0.791. Two classes in the five-class model had identical intercepts, slopes, and curvatures, effectively splitting the Chronic Low Engagement class in two (Figure 3d; Supplementary Table S2). The five-class model includes the four-class model as a special case. The identical likelihoods therefore indicate that the starting values used did not yield a distinct fifth trajectory.

**Figure 3.**
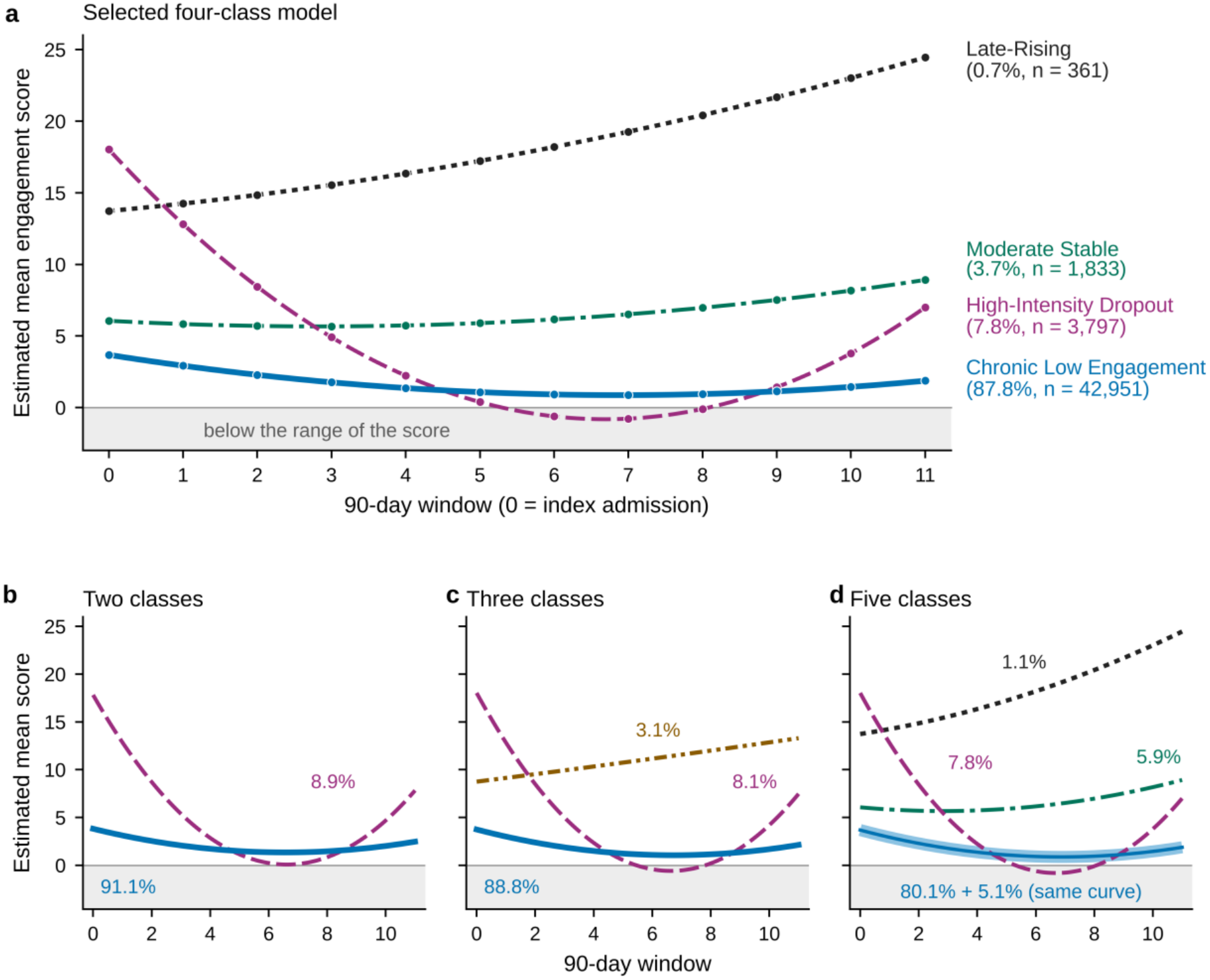
Engagement trajectories estimated by latent class mixed models (n = 48,942; 397,832 patient-windows). (a) Selected four-class model; percentages and numbers refer to patients assigned to each class by highest posterior probability. (b–d) Models with two, three, and five classes; percentages are model-estimated class proportions. In the five-class model, two classes share the same trajectory and are drawn as one line with a wide band. Fitted values below zero arise from the quadratic form and lie outside the range of the score (shaded).

**Table 5.** Fit of latent class mixed models with one to five classes (n = 48,942)

| **Classes** | **Parameters** | **Log-likelihood** | **AIC** | **BIC** | **ΔBIC<sup>a</sup>** | **ICL** | **Relative entropy** | **Estimated class proportions, %** |
|---|---|---|---|---|---|---|---|---|
| 1 | 7 | −1,059,786 | 2,119,586 | 2,119,648 | – | 2,119,648 | – | 100 |
| 2 | 11 | −1,042,769 | 2,085,559 | 2,085,656 | −33,992 | 2,089,896 | 0.938 | 91.1, 8.9 |
| 3 | 15 | −1,036,799 | 2,073,629 | 2,073,761 | −11,895 | 2,081,528 | 0.928 | 88.8, 8.1, 3.1 |
| **4** | **19** | **−1,033,814** | **2,067,666** | **2,067,833** | **−5,928** | **2,081,742** | **0.898** | **85.3, 7.8, 5.9, 1.1** |
| 5 | 23 | −1,033,814 | 2,067,674 | 2,067,876 | +43 | 2,100,747 | 0.791 | 80.1, 7.8, 5.9, 5.1, 1.1 |

The selected model is shown in bold. Class proportions are model estimates, in descending order.
<sup>a</sup>Change from the model with one class fewer. –, not applicable.
Abbreviations: AIC, Akaike information criterion; BIC, Bayesian information criterion; ICL, integrated completed likelihood.

The ICL was slightly lower for three classes (2,081,528) than for four (2,081,742). In the three-class model, a single rising trajectory representing an estimated 3.1% of patients replaced the two smallest classes (Figure 3c). We retained four classes because the BIC and AIC strongly favored this model, relative entropy exceeded 0.80, and the fourth class distinguished a stable trajectory from a steeply rising one.

The two largest classes were apparent in the two-class model and remained stable across models. In models with three to five classes, the intercept ranged from 3.68 to 3.74 for Chronic Low Engagement and from 18.02 to 18.03 for High-Intensity Dropout. For each class, fitted scores differed across these models by less than 0.5 points in every window.

### Engagement trajectories

Table 6 presents the four-class model estimates, and Figure 3a shows the fitted trajectories. All fixed effects differed significantly from zero (*P* < .001). In the Chronic Low Engagement class (42,951 patients; 87.8%), the estimated score declined from 3.68 at baseline to 0.87 in window 7 and ended at 1.87. The High-Intensity Dropout class (3,797 patients; 7.8%) had the highest initial score (18.02), which fell to 2.23 by window 4. Fitted scores were negative in windows 6 to 8, outside the possible range of the score, and then rose. Both the negative values and the subsequent rise reflect the quadratic form of the model. In the Moderate Stable class (1,833 patients; 3.7%), the estimated score changed little through window 5 and then rose from 5.9 to 8.9. Only the Late-Rising class (361 patients; 0.7%) had a positive linear slope. Its estimated score rose steadily from 13.73 to 24.45 in window 11.

**Table 6.**
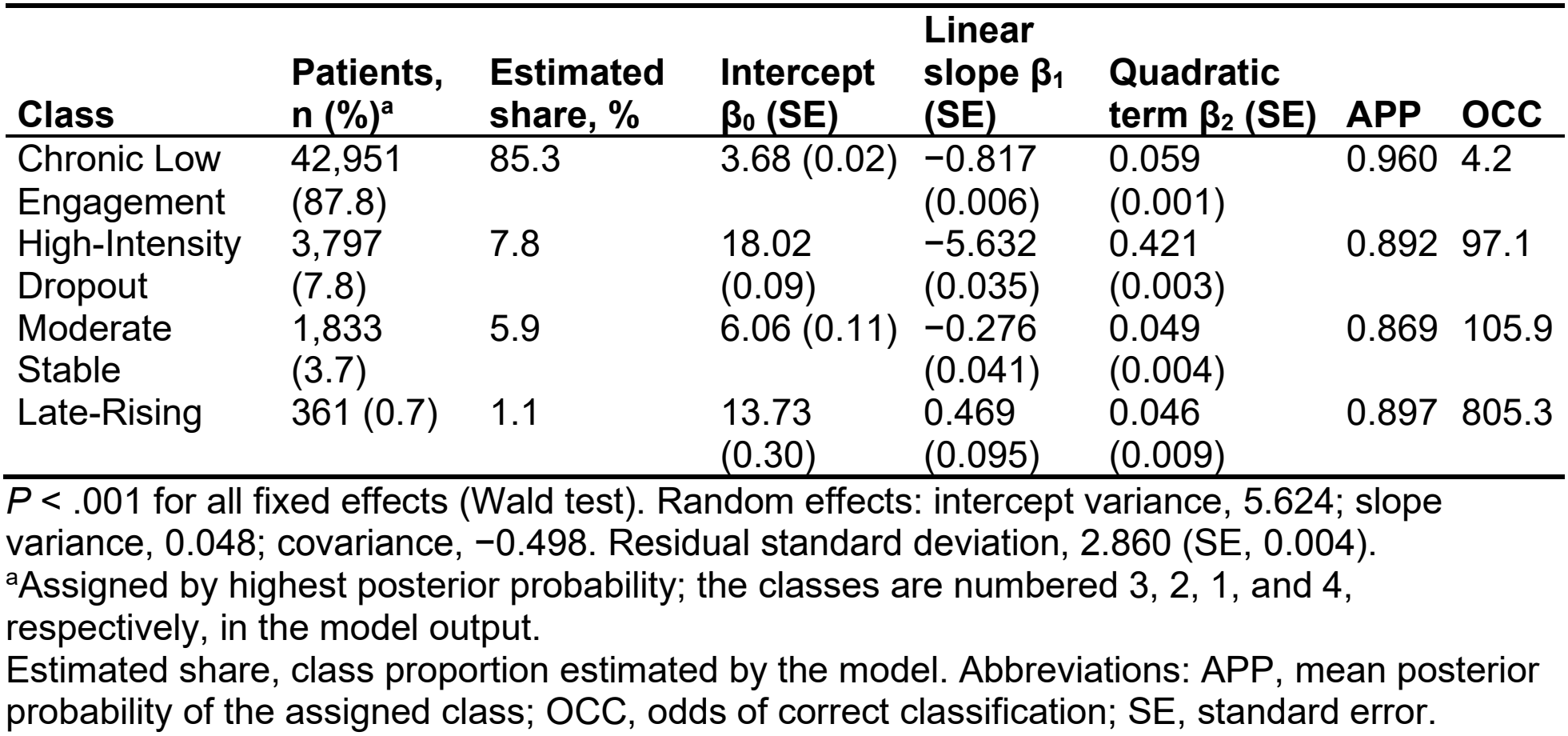
Parameter estimates and classification quality of the four-class model.

### Classification quality

The mean posterior probability of membership in the assigned class was 0.96 for Chronic Low Engagement and ranged from 0.87 to 0.90 for the other classes. No mean posterior probability of membership in an unassigned class exceeded 0.12 (Figure 4a). Across classes, the proportion of patients whose posterior probability of assignment exceeded 0.70 ranged from 80.4% to 97.0%. At the 0.90 threshold, the corresponding range was 59.6% to 89.0% (Figure 4b). The odds of correct classification ranged from 97 to 805 in the three smaller classes. For Chronic Low Engagement, the odds were 4.2, just below the recommended minimum of 5. The high estimated class proportion (85.3%) left little room for improvement over chance. The greatest uncertainty involved distinguishing Moderate Stable from Chronic Low Engagement. Patients assigned to Moderate Stable had a mean posterior probability of 0.12 of belonging to Chronic Low Engagement.

**Figure 4.**
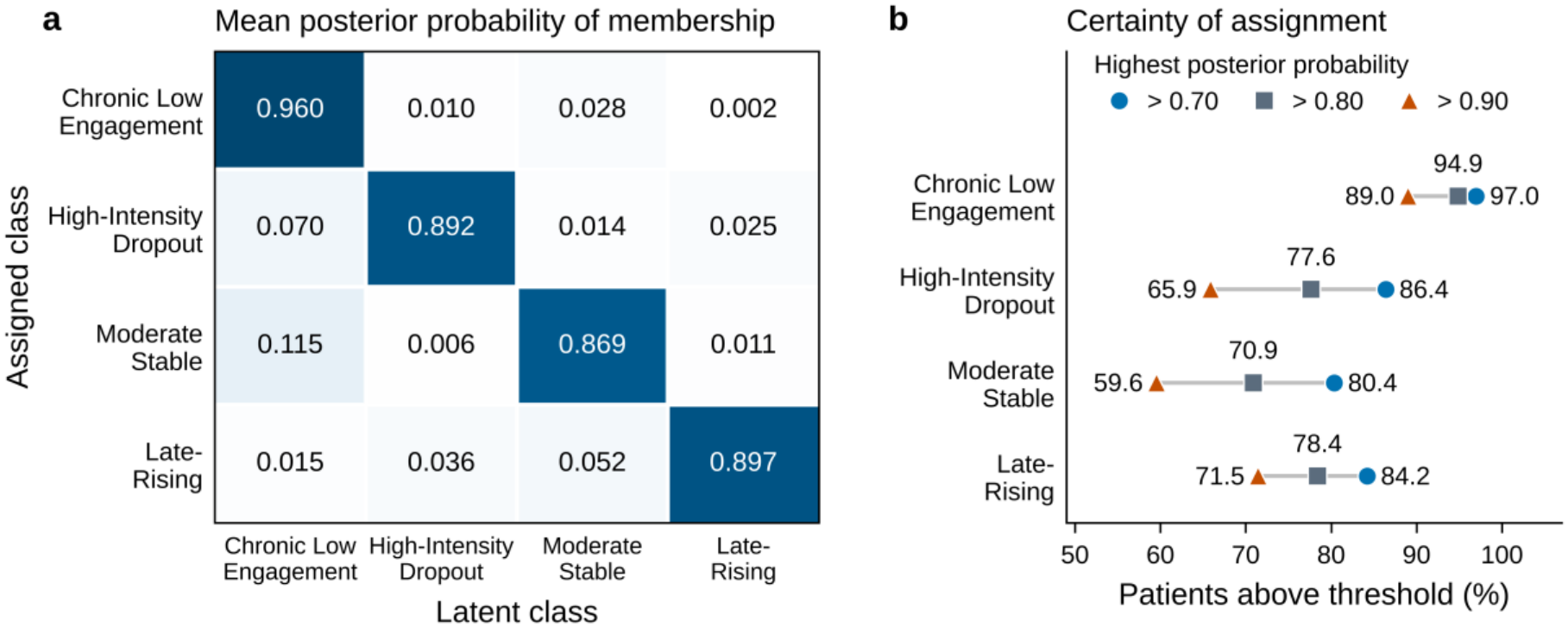
Classification quality of the four-class model. (a) Mean posterior probability of membership in each class (columns) among patients assigned to each class (rows). (b) Percentage of patients in each assigned class whose highest posterior probability exceeded 0.70, 0.80, and 0.90.

### Influence of cohort and method

K-means clustering assigned 64.3% of the 12-window subset and 67.2% of the full longitudinal cohort (32,900 patients) to the low-engagement cluster. The latent class model assigned 87.8% of the same 48,942 patients to the low-engagement class (Figure 5a). Of the overall difference of 23.5 percentage points, 3.0 points (13%) were associated with expanding the cohort and 20.5 points (87%) with changing the method. K-means clustering also assigned 67.2% of the extended sample of 42,416 patients to the low-engagement cluster (silhouette coefficient, 0.472; Davies–Bouldin index, 0.998).

**Figure 5.**
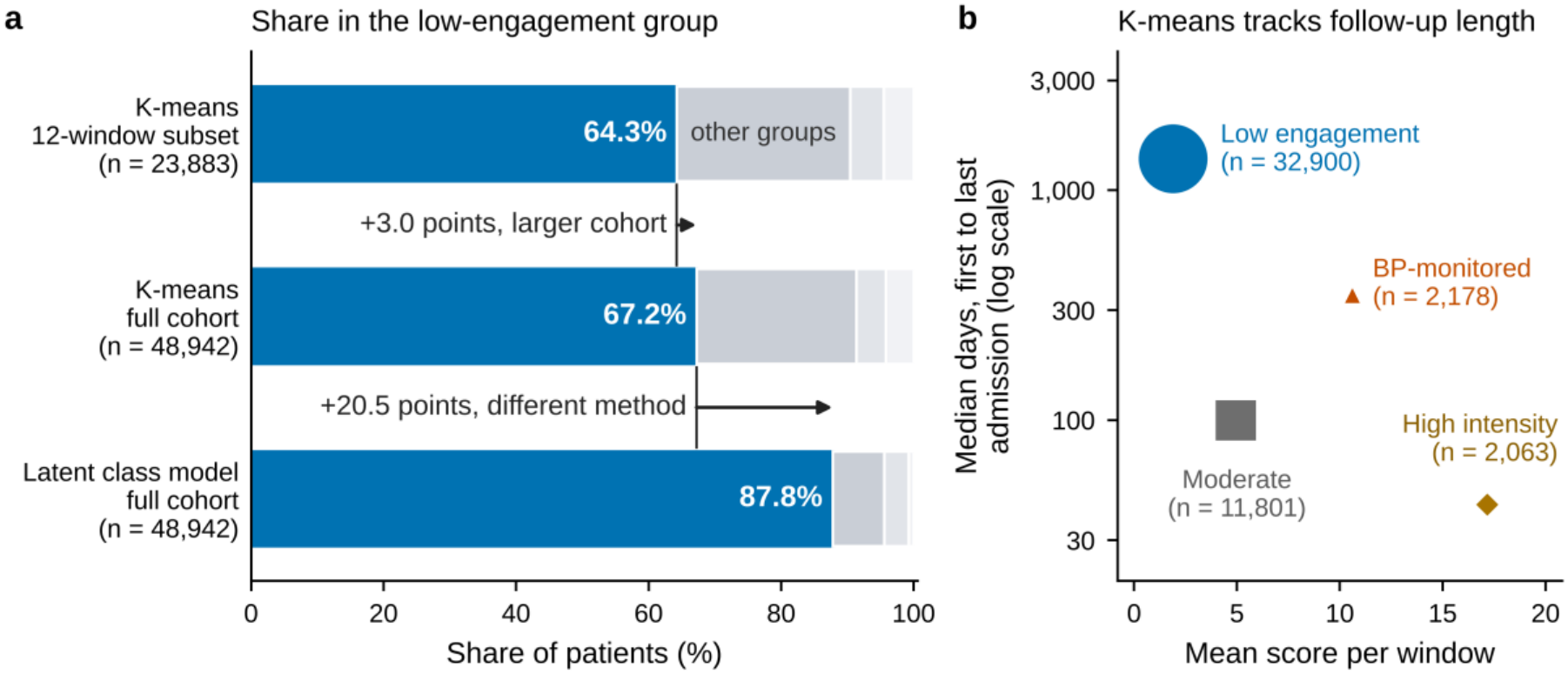
Influence of cohort and method on the size of the low-engagement group. (a) Share of patients in the low-engagement group under K-means clustering in the 12-window subset, K-means clustering in the full longitudinal cohort, and the latent class model in the full longitudinal cohort; differences are percentage points calculated from unrounded shares. (b) Mean engagement score and median time from first to last admission for the four K-means clusters in the full longitudinal cohort; marker area reflects the number of patients. BP, blood pressure.

In the full cohort, the K-means clusters differed in both observation time and engagement (Figure 5b; Supplementary Table S3). The median interval between first and last admission was 1,371 days in the low-engagement cluster and ranged from 43 to 351 days in the other three clusters. The index window therefore contributed more to each patient’s averages in those three clusters.

### In-hospital mortality

Of the 42,416 patients in the extended sample, 3,060 (7.2%) died in the hospital. Mortality was 5.0% in the low-engagement cluster, 9.6% in the moderate-engagement cluster, and 17.3% and 18.2% in the two high-engagement clusters (χ2 = 910.1, *df* = 3, *P* < .001; Cramér’s *V* = 0.15; Table 7). Compared with the low-engagement cluster, the risk ratios for the other three clusters were 1.92 (95% CI, 1.77–2.07), 3.47 (95% CI, 3.11–3.87), and 3.65 (95% CI, 3.26–4.08), respectively. Patients in the low-engagement cluster had a mean engagement score of 1.71 and a mean of 4.4 admissions. In the cluster with the highest mortality, the corresponding means were 10.70 and 7.1.

**Table 7.** In-hospital mortality by K-means engagement cluster in the extended sample (n = 42,416)

| **Cluster<sup>a</sup>** | **Patients, n (%)** | **Deaths, n** | **Mortality, % (95% CI)** | **Risk difference, percentage points** | **Risk ratio (95% CI)** |
|---|---|---|---|---|---|
| Low engagement | 28,509 (67.2) | 1,425 | 5.0 (4.8–5.3) | Reference | 1.00 (reference) |
| Moderate engagement | 10,207 (24.1) | 978 | 9.6 (9.0–10.2) | 4.6 | 1.92 (1.77–2.07) |
| High engagement, cluster A | 1,951 (4.6) | 338 | 17.3 (15.7–19.1) | 12.3 | 3.47 (3.11–3.87) |
| High engagement, cluster B | 1,749 (4.1) | 319 | 18.2 (16.5–20.1) | 13.2 | 3.65 (3.26–4.08) |
| All patients | 42,416 (100) | 3,060 | 7.2 (7.0–7.5) | – | – |

χ<sup>2</sup> = 910.1, *df* = 3, *P* < .001; Cramér’s *V* = 0.15. Estimates are unadjusted.
<sup>a</sup>In the clustering output the clusters are numbered 0, 3, 1, and 2, respectively. –, not applicable.
Abbreviation: CI, confidence interval.

## DISCUSSION

### Principal findings

Among the cohort with hypertension and repeated hospital admissions, we identified four trajectories of recorded engagement. Nearly nine in ten patients followed a trajectory characterized by low engagement and an early decline. The two largest classes appeared in every multiclass model, whereas the two smallest emerged as distinct trajectories only after we added a fourth class. The estimated proportion of patients with low engagement depended far more on the analytic method than on cohort selection. Patients with more recorded contact also had higher in-hospital mortality, suggesting that intensive contact in these records may reflect illness severity rather than successful engagement.

### Interpreting low recorded engagement

Trajectory studies of hypertension care commonly identify groups with low health care use, but the estimated proportions vary widely. A study of outpatient visits over one year found a stable pattern of low use in 34.7% of patients [17]. An analysis of insurance records over six years found persistently low continuity of care in 52.1% [18]. Our higher estimate of 87.8% likely reflects the data source. MIMIC-IV centers on admissions to a tertiary hospital and captures outpatient contact only through OMR entries. Patients who regularly see a primary care physician elsewhere could therefore appear disengaged [44]. Our estimate describes infrequent contact with this hospital system between admissions and cannot establish whether patients went without care. By design, patients in the Severe Early Dropouts cluster had a recorded event at least 990 days after the index date. For half of these patients, at least 5.5 years elapsed between their first and last admissions. They returned to the hospital system sporadically. For a hospital-based program, the concern is the long interval between admissions without documented monitoring, even when patients eventually return. In a recent EHR study of hypertension, 79.2% of patients had less than 24 months of follow-up, and censoring was most common in the groups with the least contact [19]. In our cohort, 51.2% of patients contributed fewer than 12 windows.

### Cohort and method

Differences between K-means and latent class estimates may reflect the greater flexibility of model-based methods or differences in the samples analyzed. Applying both methods to the same patients allowed us to distinguish these contributions. Expanding the cohort accounted for 3.0 of the 23.5 percentage points. The remaining 20.5 points, equivalent to a net difference of 10,051 patients, were associated with the analytic method. This estimate includes any contribution of the observation period because we averaged K-means features over each patient’s entire panel but fitted the latent class model to windows 0 to 11.

Panel length may help explain the discrepancy. In a panel of only one or two windows, the index admission dominates the averages used by K-means, grouping the patient with intensive users. The same index window followed by years of sparse contact yields a low average. The latent class model accounts for time since the index date. A score of 4 or 5 in window 0 is typical of Chronic Low Engagement, so even a short record can be consistent with membership in this class. The median intervals in Figure 5b support this interpretation. Neither estimate establishes the true prevalence of low engagement. K-means summarizes activity per unit of observed time, whereas the latent class model identifies the trajectory that best explains the available observations.

### Confidence in the trajectory classes

The four-class model had strong internal support. Its BIC was 5,928 lower than that of the three-class model, relative entropy was 0.898, and mean posterior probabilities for the assigned classes were at least 0.87. Several factors limit confidence in the distinction between the smaller classes. The engagement score is a skewed count with many zeros, whereas the model assumes Gaussian residuals. Growth mixture models fitted to nonnormal data can identify multiple classes even in a population with only one class [45]. The negative fitted scores for High-Intensity Dropout illustrate this mismatch. Moderate Stable and Late-Rising together accounted for only 4.5% of patients, and the ICL did not favor separating them. We used a single set of starting values for each multiclass model. Local maxima are a recognized problem in growth mixture models [46] and may explain the duplicated class in the five-class model. We therefore consider the two dominant trajectories well supported in these data and the two smaller trajectories provisional. Testing the latter will require multiple random starts, outcome distributions appropriate for zero-inflated counts or nonlinear link functions such as those available in lcmm [30], and external data.

### Engagement and mortality

Mortality increased with recorded engagement, contrary to what we would expect if the score captured effective care. This finding is consistent with evidence that patterns of health care contact convey information about illness. Ordering patterns predict survival [25], and encounter frequency can serve as a proxy for general health [26]. Mortality prediction studies in critically ill patients with hypertension have likewise examined the prognostic contributions of demographic characteristics, comorbidities, and clinical measurements [47, 48]. The study design may also explain part of the association. Death ends follow-up, and short follow-up inflates the averages used by K-means. Patients who die soon after an intensive index admission are therefore more likely to be assigned to high-engagement clusters. The mortality gradient cannot establish an effect of engagement or justify ranking the phenotypes by prognosis. A stronger analysis would define phenotypes using early windows, count deaths only after a prespecified landmark date, and adjust for age, comorbidity, and illness severity. MIMIC-IV supports such an analysis because its death records are linked to a state registry and extend to one year after the last discharge [32].

### Implications

Counts of activity in hospital records should not serve as indicators of engagement quality. Blood pressure documentation accounted for most of the score in the phenotype with the highest mean score, and mortality was highest in the most active clusters. Across all K-means phenotypes, recorded contact declined after the first 90 days, suggesting that the weeks after the index discharge may be a useful time to arrange follow-up. Strategies to improve retention in hypertension care have included patient education, appointment reminders, and team-based care [5]. Participatory research has also identified barriers to retention and potential interventions at multiple levels of the health care system [49]. Improvements in six-month retention have also been reported following the implementation of multicomponent hypertension treatment programs in primary care [50]. Current guidance emphasizes home blood pressure monitoring combined with frequent contact with a multidisciplinary team [51]. Hospital records capture neither practice. Assessing whether patients in the Chronic Low Engagement class would benefit from outreach requires information about the care they receive outside the hospital.[52] Integrating patient-generated health data, including home blood pressure readings, with EHRs could provide a more complete account of monitoring between clinical encounters [53].

### Limitations

There are several limitations. First, MIMIC-IV includes only patients admitted to the emergency department or an intensive care unit at a single tertiary center. The findings may therefore have limited applicability to community hospitals, primary care settings, or other populations. The absence of records from other care settings inflates the estimated prevalence of low engagement. Second, the OMR blood pressure entries combine inpatient and outpatient readings and do not represent standardized measurements [54]. Drug orders document intended treatment but provide no evidence of dispensing, administration, or adherence. Third, each panel ended with a recorded event, ensuring that the final window was never empty. If illness influenced whether patients were observed, the missing-at-random assumption may have been violated. We assessed sensitivity to window length only for K-means clustering and included all adults in that analysis. About 45% had a single admission and thus similar features across window lengths, which may have led us to overestimate stability.

## CONCLUSIONS

Among adults with hypertension and repeated admissions in MIMIC-IV, nearly nine in ten followed a trajectory of low recorded engagement with an early decline. This pattern was stable across latent class models, yet estimates of its prevalence differed when we applied two standard methods to the same patients. Intensive recorded contact was associated with higher in-hospital mortality. Hospital-based engagement phenotypes can characterize discontinuities in care across large populations.

## Data Availability

https://mimic.physionet.org/

## DECLARATIONS

### Ethics approval and consent to participate

Not applicable.

### Consent for publication

This study used data from the MIMIC-IV database, a publicly available, de-identified database. As the study involved secondary analysis of existing de-identified data and did not involve direct interaction with human participants or access to identifiable private information, informed consent and Institutional Review Board (IRB) approval were waived.

### Availability of data and materials

All data are available at Medical Information Mart for Intensive Care: https://mimic.physionet.org/. The code is available at: https://github.com/rspraneethk2076/MIMIC_Analysis.

### Competing interests

None.

### Funding

None.

### Authors’ contributions

JY developed the study. SK and JY contributed to the data analyses, interpretation of the results, and the writing of the manuscript. All authors approved the final version of the manuscript.

## Acknowledgements

None.

## Supplementary tables

**Supplementary Table S1.** Sensitivity of the K-means phenotypes to window length (n = 89,373)

| **Window length, days** | **Patients** | **Silhouette coefficient** | **ARI versus 90-day solution** |
|---|---|---|---|
| 30 | 89,373 | 0.806 | 1.000 |
| 60 | 89,373 | 0.760 | 1.000 |
| 90 | 89,373 | 0.733 | Reference |
| 180 | 89,373 | 0.702 | 0.422 |

Abbreviation: ARI, adjusted Rand index.

**Supplementary Table S2.** Estimates from latent class mixed models with one to five classes (n = 48,942)

| **Class** | **Estimated proportion, %** | **Intercept (SE)** | **Linear slope (SE)** | **Quadratic term (SE)** |
|---|---|---|---|---|
| *One class (18 iterations). Intercept variance, 14.753; slope variance, 0.161; covariance, −1.346; residual SD, 2.995* |  |  |  |  |
| Single class | 100 | 5.000 (0.020) | −1.039 (0.005) | 0.07400 (0.00047) |
| *Two classes (56 iterations). Intercept variance, 6.233; slope variance, 0.055; covariance, −0.371; residual SD, 2.870* |  |  |  |  |
| Chronic Low Engagement | 91.1 | 3.812 (0.018) | −0.753 (0.006) | 0.05735 (0.00049) |
| High-Intensity Dropout | 8.9 | 17.818 (0.082) | −5.359 (0.035) | 0.40461 (0.00350) |
| *Three classes (205 iterations). Intercept variance, 5.937; slope variance, 0.056; covariance, −0.494; residual SD, 2.858* |  |  |  |  |
| Chronic Low Engagement | 88.8 | 3.737 (0.018) | −0.800 (0.006) | 0.05937 (0.00049) |
| High-Intensity Dropout | 8.1 | 18.028 (0.086) | −5.614 (0.035) | 0.42312 (0.00338) |
| Rising<sup>a</sup> | 3.1 | 8.744 (0.140) | 0.386 (0.052) | 0.00251 (0.00579) |
| *Four classes (271 iterations). Intercept variance, 5.624; slope variance, 0.048; covariance, −0.498; residual SD, 2.860* |  |  |  |  |
| Chronic Low Engagement | 85.3 | 3.679 (0.018) | −0.817 (0.006) | 0.05931 (0.00051) |
| High-Intensity Dropout | 7.8 | 18.025 (0.089) | −5.632 (0.035) | 0.42086 (0.00333) |
| Moderate Stable | 5.9 | 6.059 (0.106) | −0.276 (0.041) | 0.04868 (0.00411) |
| Late-Rising | 1.1 | 13.729 (0.296) | 0.469 (0.095) | 0.04597 (0.00915) |
| *Five classes (149 iterations). Intercept variance, 5.624; slope variance, 0.048; covariance, −0.498; residual SD, 2.860* |  |  |  |  |
| Chronic Low Engagement, part 1 | 80.1 | 3.679 (0.023) | −0.817 (0.008) | 0.05931 (0.00067) |
| Chronic Low Engagement, part 2 | 5.1 | 3.679 (0.229) | −0.817 (0.087) | 0.05931 (0.00671) |
| High-Intensity Dropout | 7.8 | 18.025 (0.089) | −5.632 (0.035) | 0.42086 (0.00333) |
| Moderate Stable | 5.9 | 6.059 (0.105) | −0.276 (0.039) | 0.04868 (0.00391) |
| Late-Rising | 1.1 | 13.729 (0.298) | 0.469 (0.096) | 0.04597 (0.00926) |

Class names in the two-class, three-class, and five-class models follow the corresponding classes of the four-class model.
<sup>a</sup>The quadratic term of this class did not differ from zero (*P* = .66); *P* < .001 for all other fixed effects.
Abbreviations: SD, standard deviation; SE, standard error.

**Supplementary Table S3.** K-means clusters in the full longitudinal cohort (n = 48,942)

| **Characteristic** | **Low engagement** | **Moderate engagement** | **BP-monitored** | **High intensity** |
|---|---|---|---|---|
| Patients, n (%) | 32,900 (67.2) | 11,801 (24.1) | 2,178 (4.5) | 2,063 (4.2) |
| *Mean per 90-day window* |  |  |  |  |
| Engagement score | 1.90 | 4.93 | 10.61 | 17.15 |
| Hospital admissions | 0.29 | 1.58 | 1.06 | 2.44 |
| Blood pressure readings | 1.04 | 0.77 | 7.92 | 0.94 |
| Antihypertensive orders | 0.57 | 2.59 | 1.63 | 13.77 |
| *Percentage of windows* |  |  |  |  |
| Without an admission | 78.4 | 15.6 | 45.0 | 2.8 |
| Care-gap windows | 63.7 | 3.1 | 25.9 | 0.1 |
| *Entire observation period<sup>a</sup>* |  |  |  |  |
| Admissions, mean | 4.7 | 4.7 | 6.8 | 3.4 |
| Admissions, median | 3 | 2 | 5 | 2 |
| First to last admission, days, median | 1,371 | 100 | 351 | 43 |
| Patients with a care gap, % | 90.6 | 25.5 | 54.2 | 1.2 |

Features were averaged over each patient’s entire panel.
<sup>a</sup>Calculated for the 48,846 patients who also met the refined code definition (32,843, 11,769, 2,173, and 2,061, respectively).
Abbreviation: BP, blood pressure.

## Notes

### Competing Interest Statement

The authors have declared no competing interest.

